# Prevalence and Determinants of HIV Testing during Antenatal Care in the Democratic Republic of the Congo: A cross-sectional analysis of the Demographic and Health Survey 2023-2024

**DOI:** 10.64898/2026.12.19.26370972

**Authors:** Ahadi Gezibwa, Anke Rotsaert, Lenka Beňová

## Abstract

HIV testing during antenatal care (ANC) is essential for preventing mother-to-child transmission (PMTCT) of HIV. Despite expanded PMTCT services in the Democratic Republic of the Congo (DRC), testing uptake during pregnancy remains low: the 2023–2024 Demographic and Health Survey (DHS) found that 84% of women attended ANC; however, 25% of all women who had a living birth in the 2 years preceding the survey were tested and received results. This study estimated the prevalence of HIV testing and receipt of results during ANC, measured socioeconomic and geographic inequities, and identified its determinants in the DRC.

This cross-sectional study used secondary data from the 2023–2024 DRC DHS. We included women aged 15–49 who had a live birth in the two years before the survey and attended at least one ANC visit. The outcome was self-reported HIV testing during ANC and receipt of results. We selected independent variables using Andersen’s Behavioural Model and examined them through the PROGRESS-Plus equity framework. We used bivariate and multivariable logistic regression and accounted for sampling weights, clustering, and stratification.

Among 6,559 women, the prevalence of HIV testing with receipt of results during ANC was 32.0% (95% CI: 29.0–35.3); 65.9% were not tested, and 2.1% were tested but did not receive results.

Marked inequalities emerged across socioeconomic, geographic, and social dimensions. Women in the poorest households had significantly lower odds of testing than in the richest (aOR=0.18; 95% CI: 0.10–0.31), as did rural women compared with urban women (aOR=0.59; 95% CI: 0.43–0.81), and adolescents aged less than 20 compared with women aged 35–49 (aOR=0.61; 95% CI: 0.42–0.89).

Higher education (aOR=3.61; 95% CI: 2.07–6.29), digital exposure (aOR=1.78; 95% CI: 1.42–2.24) and no discriminatory attitude towards PLHIV (aOR=2.61; 95% CI: 2.06–3.30) were positively associated with testing, while attending fewer than four ANC visits reduced the odds (aOR=0.68; 95% CI: 0.53– 0.86).

HIV testing and receipt of results during ANC in the DRC remain low, with persistent socioeconomic, geographic and social inequalities: two-thirds of women who accessed ANC left without knowing their HIV status. Addressing this gap requires interventions beyond facility-based services, including tackling informal costs that limit the affordability of nominally free testing, which the study could not measure, alongside broader socioeconomic determinants and equity-focused, subnational strategies to accelerate the elimination of mother-to-child HIV transmission.

## Introduction

Prevention of mother-to-child transmission (PMTCT) of HIV is among the most significant achievements of the global HIV response[1]. Since PMTCT was first recommended in the mid-1980s, routine HIV testing during antenatal care (ANC), followed by immediate antiretroviral therapy (ART) initiation, has substantially reduced paediatric HIV infections and HIV-related maternal mortality[1]. However, access to HIV testing during ANC still varies widely across socioeconomic, geographic, and demographic groups, raising serious equity concerns in low– and middle-income countries[2], posing a major challenge to achieving equitable elimination of vertical HIV transmission. HIV remains a major global challenge, with an estimated 40.8 million people living with HIV in 2024, 53% of whom were women and girls, and about 84% of pregnant women living with HIV had access to ART to prevent transmission to their children[3–5]. An estimated 1.3 million women and girls living with HIV become pregnant each year; without intervention, the mother-to-child transmission (MTCT) risk ranges from 15–45%[6]. But early testing that enables prompt ART can reduce this to below 5% in optimal program settings[5,7]. Accordingly, the UNAIDS 95-95-95 targets emphasise universal HIV diagnosis and treatment, with ANC providing a critical opportunity to identify women living with HIV early in pregnancy[3,4].

PMTCT coverage varies markedly by region; sub-Saharan Africa accounted for most new paediatric HIV infections in 2024[3,4]. Eastern and Southern Africa achieved 93% PMTCT coverage yet remained above the 5% elimination threshold, while West and Central Africa’s coverage of only 56% corresponded to an MTCT rate of 21%, more than four times the 2030 target [2].The DRC, among the earliest African countries to report HIV cases in the 1980s, has expanded its PMTCT program since 2003[8,9], adopting WHO-recommended Option A (2010) and Option B+ (2013) [10,11] and, more recently, “Treat All” for immediate lifelong ART regardless of CD4 count[12]. These guidelines recommend provider-initiated counselling and testing (PICT) for PMTCT in DRC. PICT is recommended during the first trimester, following the opt-out principle, and is repeated during the third trimester or 3 months after the first test [12,13]. Yet, DRC has one of the lowest PMTCT coverage rates in West and Central Africa (32%), accounting for over 20% of new infant HIV infections and nearly 17% of AIDS-related child deaths in the subregion[2]. The 2023–2024 DHS reported that 84% of women who had a birth in the previous two years received antenatal care from a skilled provider. Among women aged 15–49 who had given birth during this period, 25% were tested for HIV and received their results[14], compared with about 13% in 2013–2014[15]. Although the denominators are different, this paradox of high ANC attendance alongside low testing uptake was reflected nationally: of 3.8 million women who attended ANC in 2022, only 1.5 million were tested[12,16].

Both demand– and supply-side factors affect testing uptake. Demand factors include education, wealth, media, and HIV knowledge; supply factors include provider-initiated testing, ANC visits, and service integration[12,17,18]. Stockouts, staff shortages, poor counselling, negative provider attitudes, and geographic barriers such as rural residence and distance limit uptake [12,19].

However, most evidence comes from regional or multi-country studies, and DRC-specific data remain limited. Existing DRC studies are largely region-specific or outdated: A retrospective study among pregnant women attending ANC in 18 maternities in Katanga Province in 2017 found that 50.1% were counselled for HIV testing, of whom 98.5% were tested[19]; Mudji et al. in 2023 examined individual-level predictors associated with HIV testing among pregnant women who attended ANC at Vanga Hospital in Kwilu Province without assessing socioeconomic inequality[13]; and testing in Kinshasa was reported as routinely offered and accepted [20]. To our knowledge, no prior study has applied an equity-focused framework to nationally representative DRC data to systematically examine socioeconomic, geographic, and health-service inequities in ANC HIV testing.

This study aimed to examine the prevalence, inequities and determinants of HIV testing and receipt of results during ANC among women who had a live birth in the two years preceding the 2023 – 2024 DRC DHS. Specifically, we estimated the national and regional prevalence of HIV testing with receipt of results among ANC attendees; quantified absolute and relative inequalities in testing by household wealth, education, place of residence and region; and identified factors independently associated with testing, using Andersen‘s Behavioural Model and the PROGRESS-Plus framework. The findings aim to generate policy-relevant evidence, strengthen PMTCT integration within ANC services, guide interventions for underserved groups, and support progress toward eliminating mother-to-child HIV transmission in the DRC.

## Methods and Materials

### Study design

This was a cross-sectional analytical study based on secondary data from the Democratic Republic of Congo DHS 2023–2024 and reported following STROBE recommendations.

### Data source

We used data from the most recent DHS from the DRC (2023-2024), conducted using a nationwide, representative, stratified, multilevel cluster sampling design[14]. The survey was designed to provide reliable estimates at both national and provincial levels across the 26 provinces; each considered a separate study domain. Within each province, stratification was applied by urban and rural residence. A total of 780 clusters (224 urban and 556 rural) were selected, from which 26,520 households were systematically sampled. All women aged 15-49 years who were usual residents or present in selected households the night before the survey were eligible for an interview. The data were collected between October 2023 and February 2024. We applied sampling weights and survey design adjustments (clustering and stratification) in all analyses to account for the complex sampling design[14].

### Study population

For this study, we used the individual recode file (women aged 15-49 at the time of the survey). The unit of analysis included women who had a live birth in the 2 years preceding the survey, attended at least one ANC visit during their recent pregnancy, and had a valid HIV test result (yes or no). All women who did not meet the above criteria were excluded. Seven women with a value of 98 were added to the third trimester for the variable timing of ANC during the data selection process. Other variables did not have missing values.

### Conceptual Framework

This study was guided by Andersen’s Behavioural Model of Health Service Utilisation and the PROGRESS-Plus framework [21,22] to select variables needed for the study. These frameworks were combined to examine not only the determinants of HIV testing during ANC in the DRC, but also the equity dimensions of access to HIV testing services. Integrating these models enabled the study to capture individual and systemic influences on HIV testing, as well as disparities across population groups, by explaining who was left behind and why (Fig. 1).

**Fig. 1.**
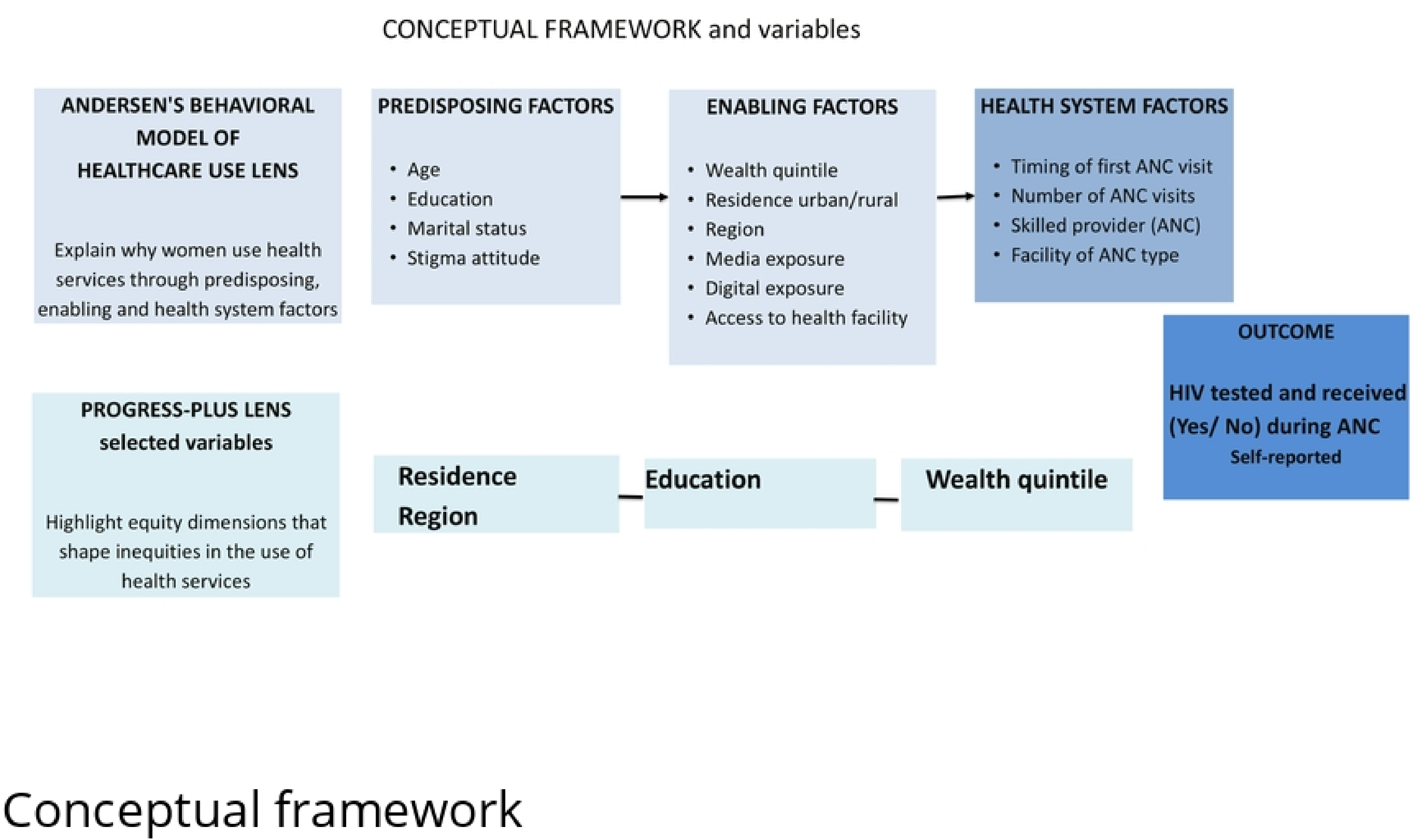
Adapted and combined Andersen’s behavioural model and PROGRESS-Plus frameworks [21,22].

### Outcome

The primary outcome, HIV testing during ANC and receipt of test results, was constructed by combining two self-reported variables: whether the respondent was tested for HIV at any point during ANC and whether she received the result. The variable was coded 1 (yes) if the respondent reported both being tested and receiving the result during ANC; 0 (no) when the respondent was not tested, or the test was done, but the result was not received.

### Independent variables

We selected independent variables using a combination of Andersen’s Behavioural Model of Health Services Use and the PROGRESS-Plus equity framework (Figure 1)[21–24]. We derived all variables from the DRC DHS codebook and categorised them according to prior literature, constructing composite variables where appropriate [14]. We grouped the variables into predisposing, enabling, and health-system factors.

#### Predisposing Factors

included maternal age calculated at pregnancy [25,26]women’s education level at the time of the survey [27,28] marital status at the time of the survey[29] and discriminatory attitudes toward people living with HIV(PLHIV) [28,30].

#### Enabling Factors

included household wealth quintile [25,30,31], traditional media exposure (radio, television and newspapers) [27,30]. Digital exposure (owning a mobile phone and/or access to the internet) [25,32,33], access to health facility barriers [34,35], place of residence [27,28], region: the 26 provinces were grouped into five geographical regions (West, North, East, South, and Central) [36,37] because of low numbers in some provinces and to facilitate our regression analysis. Where: West region (Kinshasa, Kongo-Central, Kwango, Kwilu and Mai-Ndombe), North region (Equateur, Nord-Ubangi, Sud-Ubangi, Mongala and Tshuapa), East region (Tshopo, Bas-Uele, Haut-Uele, Ituri, Nord-Kivu, Sud-Kivu and Maniema and Tanganyika), South region (Haut-Katanga, Haut-Lomami and Lualaba) and Central region (Lomami, Sankuru, Kasai-Oriental, Kasai, and Kasai-Central).

#### Health-system factors

included ANC facility type, ANC provider type [38], timing of the first ANC visit [39,40]and number of ANC visits used as per DHS [41].

### Statistical Analysis

We analyzed the data using R 4.5.1[42], adjusting for survey sampling weights, clustering, and stratification. We conducted descriptive analyses of categorical variables to examine women’s socio-demographic characteristics and presented results as unweighted frequencies and weighted percentages. We analyzed the prevalence of HIV testing and receipt of results, presenting the results as percentages with their 95% CIs and p-values.

We conducted equity analysis using selected PROGRESS-Plus dimensions, including wealth quintile, educational level, place of residence, and region. We selected these dimensions deliberately, based on the study objectives and the availability of relevant variables in the DHS 2023–2024 dataset. We calculated weighted prevalence estimates for each subgroup. We measured absolute inequalities as percentage-point differences and assessed relative inequalities using prevalence ratios comparing the most and least advantaged groups. Equity gradients were examined for wealth and education, as these represent ordered socioeconomic hierarchies [44]. Lower education was compared with higher education to assess inequalities across education groups.

We used logistic regression to examine associations between the independent variables and the outcome. First, we conducted bivariate analyses to assess associations between the independent variables and the outcome. We then conducted multivariate analysis using a hierarchical block-entry sequence based on Andersen’s Behavioural Model. Model 1 (M1) included only predisposing factors (age group, education level, discriminatory attitude, and marital status at the time of the survey).

Next, Model 2 (M2) added enabling factors (wealth quintile, region, residence type, traditional media exposure, digital exposure, perceived healthcare access barriers), building on the previous model. Finally, Model 3 (M3) added health system factors significantly associated with the outcome (ANC facility type, timing of first ANC visit, and number of ANC visits) to M2. No sensitivity analyses or interactions were assessed.

### Ethical Approval

The 2023–2024 DRC DHS was conducted with permission from the relevant national authorities and in accordance with the DHS Program’s ethical procedures. Ethical review and informed consent procedures for the survey were implemented by the relevant national authorities and the Institutional Review Board (IRB) of ICF, the organization implementing the DHS Program. Further information on the DHS Program’s procedures for protecting the privacy and confidentiality of survey respondents is available from the DHS Program[14]. For this study, we obtained authorization to access the DHS dataset through the DHS Program’s data request process. This study analyzed secondary, anonymized, publicly available data, with no direct contact with participants and no access to personally identifiable information. The Institutional Review Board of the Institute of Tropical Medicine (ITM), Antwerp, Belgium, reviewed and approved this research (Reference No. 1990/26) before analysis began.

## Results

### Description of the study population

Overall, 6,559 women were included in this study (Fig. 2). The outcome was defined as binary (yes, no), with 1,434 who tested and received the result being (yes), and (no) if reported not being tested, 4982 and if tested but did not receive the result, 143. The unit of analysis included women who had a live birth in the 2 years preceding the survey, attended at least one ANC visit during their recent pregnancy, and had a valid HIV test result. All women who did not meet the above criteria were excluded.

**Fig. 2.**
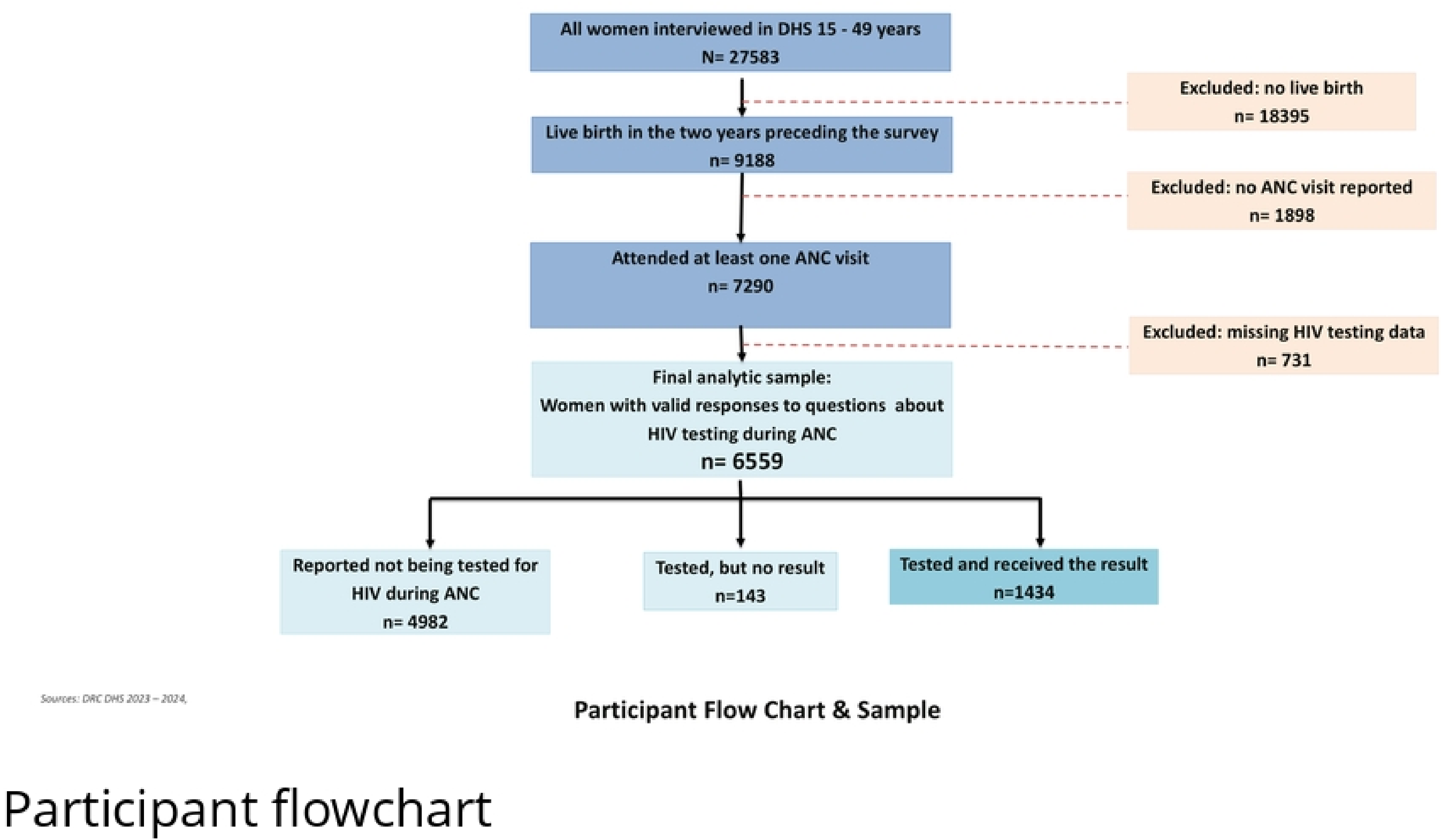
Flowchart of participant selection, DRC DHS 2023-2024.

The mean age of participants at the time of pregnancy was 26.3 years (SD=7.0), and 67.2% (n=4,282) were aged 20–34 years (Table 1). About half had a secondary education (55.4%, n=3,335). Weighted proportions across quintiles ranged from 18.4% to 22.4%. The weighted proportions of women across wealth quintiles were roughly equal, mirroring how this variable was designed to divide households into equal-sized groups. Additionally, 72.2% (n=5,073) reported no exposure to traditional media sources, including radio, television, or newspapers/magazines; 65.0% (n=4,605) were from rural areas, and 54.8% (n=3,317) attended four or more ANC visits.

**Table 1.** Characteristics of women aged 15-49 years with a live birth in the two years preceding the survey who attended at least one ANC visit, DRC DHS 2023 – 2024 (n=6,559)

| **Sample characteristic** | **Frequency** | **Weighted %** |
|---|---|---|
| **Age group at time of pregnancy (in years)** |  |  |
| <20 | 1,351 | 19.0 |
| 20-34 | 4,282 | 67.2 |
| 35-49 | 926 | 13.8 |
| **Education level** |  |  |
| No education | 995 | 13.7 |
| Primary | 2,051 | 25.8 |
| Secondary | 3,335 | 55.4 |
| Higher | 178 | 5.2 |
| **Marital status at time of survey** |  |  |
| Not married or cohabiting | 882 | 15.0 |
| Married or cohabiting | 5,677 | 85.0 |
| **Discriminatory attitude towards PLHIV** |  |  |
| Yes | 4,819 | 69.5 |
| No | 1,740 | 30.5 |
| **Household wealth quintile** |  |  |
| Poorest | 1,721 | 19.2 |
| Poorer | 1,592 | 19.2 |
| Middle | 1,478 | 20.7 |
| Richer | 1,139 | 22.4 |
| Richest | 629 | 18.4 |
| **Traditional media exposure** |  |  |
| Not exposed | 5,073 | 72.2 |
| Exposed | 1,486 | 27.8 |
| **Digital exposure** |  |  |
| No digital exposure | 5,102 | 68.9 |
| Digital exposure | 1,457 | 31.1 |
| **Access to a health facility** |  |  |
| No barrier | 1,553 | 28.4 |
| Barrier present | 5,006 | 71.6 |
| **Residence** |  |  |
| Urban | 1,954 | 35.0 |
| Rural | 4,605 | 65.0 |
| **Regional group** |  |  |
| West | 1,068 | 27.5 |
| North | 1,258 | 10.6 |
| East | 2,118 | 31.3 |
| South | 851 | 15.2 |
| Central | 1,264 | 15.5 |
| **Facility of ANC** |  |  |
| Public facility only | 5,559 | 79.1 |
| Any private/other facility | 1,000 | 20.9 |
| **ANC provider** |  |  |
| Skilled provider | 6,506 | 99.4 |
| Unskilled provider | 53 | 0.6 |
| **Timing of first ANC** |  |  |
| First trimester | 1,430 | 25.0 |
| Second trimester | 4,263 | 63.1 |
| Third trimester | 866 | 11.9 |
| **Number of ANC visits** |  |  |
| 1-3 | 3,242 | 45.2 |
| 4+ | 3,317 | 54.8 |

ANC: antenatal care, PLHIV: people living with HIV, n: frequency unweighted, %: weighted percentage

### Prevalence of HIV testing during ANC and receipt of results

Overall, 32.0% (unweighted n=1,434) of participants reported having been tested for HIV and receiving the results (Table 2). An additional 2.1% (n=143) tested but did not receive results, and 65.9% were not tested. HIV testing prevalence was higher among women aged 20–34 (35.3%) than among those aged <20 (22.2%) (p<0.001). Prevalence was also higher among women who did not report discriminatory attitudes towards people living with HIV compared to those reporting discriminatory attitudes (54.1% vs. 22.4%; p<0.001). Prevalence increased with wealth (p<0.001). It was higher among women with digital exposure (59.8%; p<0.001) and those who received at least one ANC visit in a private health facility (46.4%; p<0.001).

**Table 2.**
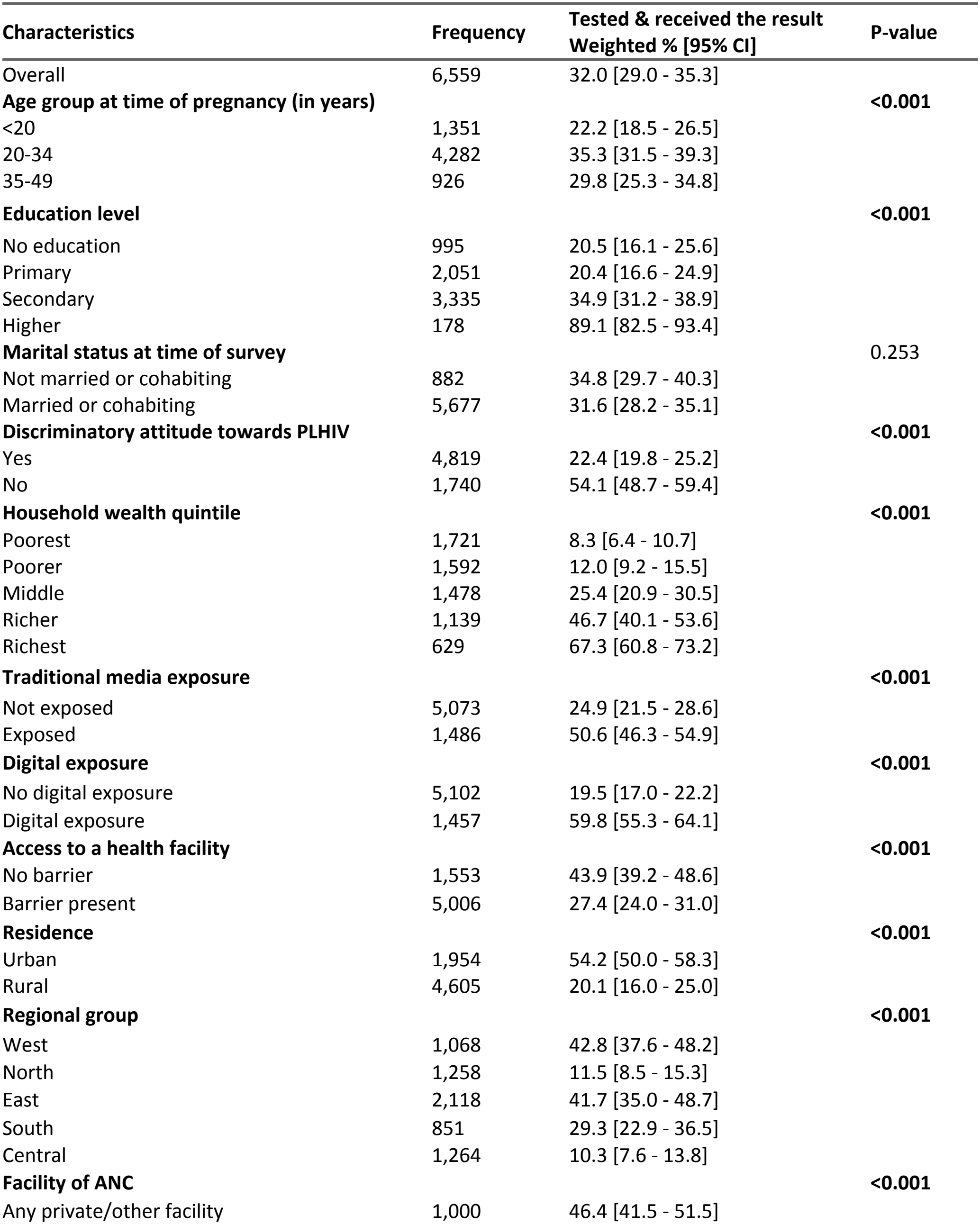
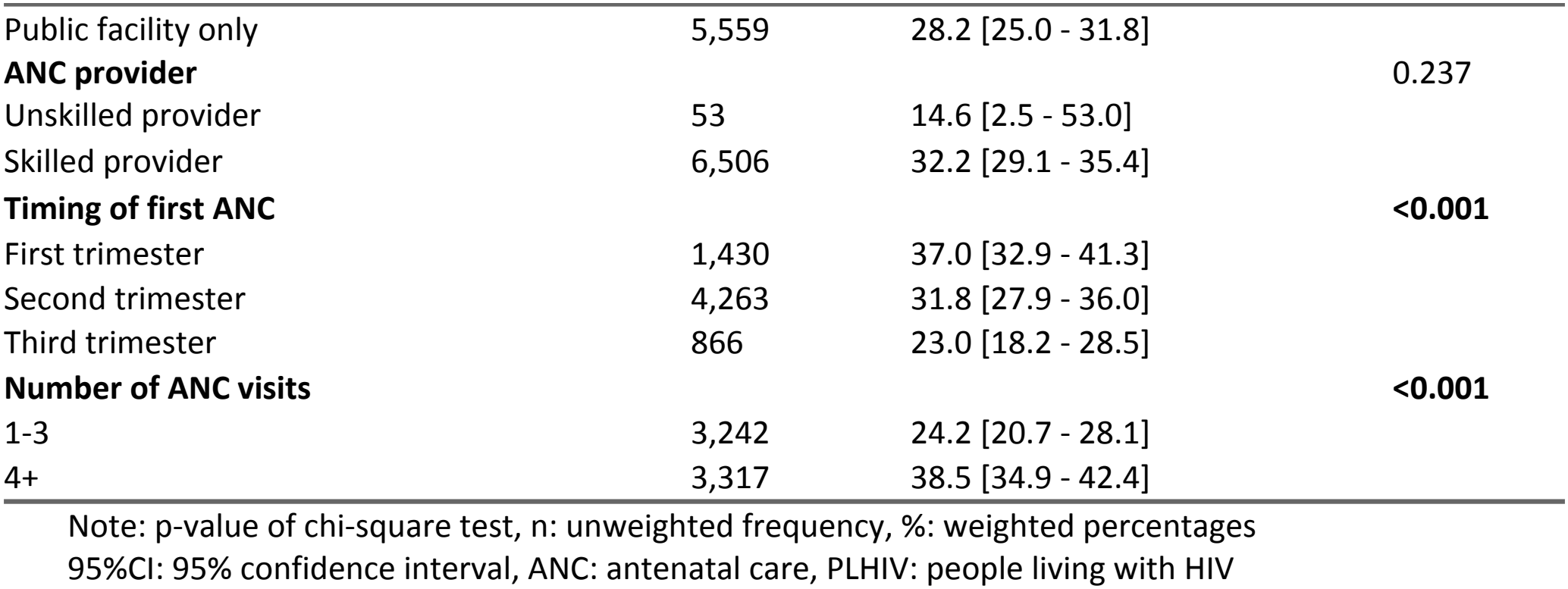
Prevalence of HIV testing and receipt of the result during antenatal care among women aged 15-49 years with a live birth in the two years preceding the survey who attended at least one ANC visit, DRC DHS 2023 – 2024 (n=6,559)

| **Characteristics** | **Frequency** | **Tested & received the result<br>Weighted % [95% CI]** | **P-value** |
|---|---|---|---|
| Overall | 6,559 | 32.0 [29.0 - 35.3] |  |
| **Age group at time of pregnancy (in years)** |  |  | **<0.001** |
| <20 | 1,351 | 22.2 [18.5 - 26.5] |  |
| 20-34 | 4,282 | 35.3 [31.5 - 39.3] |  |
| 35-49 | 926 | 29.8 [25.3 - 34.8] |  |
| **Education level** |  |  | **<0.001** |
| No education | 995 | 20.5 [16.1 - 25.6] |  |
| Primary | 2,051 | 20.4 [16.6 - 24.9] |  |
| Secondary | 3,335 | 34.9 [31.2 - 38.9] |  |
| Higher | 178 | 89.1 [82.5 - 93.4] |  |
| **Marital status at time of survey** |  |  | 0.253 |
| Not married or cohabiting | 882 | 34.8 [29.7 - 40.3] |  |
| Married or cohabiting | 5,677 | 31.6 [28.2 - 35.1] |  |
| **Discriminatory attitude towards PLHIV** |  |  | **<0.001** |
| Yes | 4,819 | 22.4 [19.8 - 25.2] |  |
| No | 1,740 | 54.1 [48.7 - 59.4] |  |
| **Household wealth quintile** |  |  | **<0.001** |
| Poorest | 1,721 | 8.3 [6.4 - 10.7] |  |
| Poorer | 1,592 | 12.0 [9.2 - 15.5] |  |
| Middle | 1,478 | 25.4 [20.9 - 30.5] |  |
| Richer | 1,139 | 46.7 [40.1 - 53.6] |  |
| Richest | 629 | 67.3 [60.8 - 73.2] |  |
| **Traditional media exposure** |  |  | **<0.001** |
| Not exposed | 5,073 | 24.9 [21.5 - 28.6] |  |
| Exposed | 1,486 | 50.6 [46.3 - 54.9] |  |
| **Digital exposure** |  |  | **<0.001** |
| No digital exposure | 5,102 | 19.5 [17.0 - 22.2] |  |
| Digital exposure | 1,457 | 59.8 [55.3 - 64.1] |  |
| **Access to a health facility** |  |  | **<0.001** |
| No barrier | 1,553 | 43.9 [39.2 - 48.6] |  |
| Barrier present | 5,006 | 27.4 [24.0 - 31.0] |  |
| **Residence** |  |  | **<0.001** |
| Urban | 1,954 | 54.2 [50.0 - 58.3] |  |
| Rural | 4,605 | 20.1 [16.0 - 25.0] |  |
| **Regional group** |  |  | **<0.001** |
| West | 1,068 | 42.8 [37.6 - 48.2] |  |
| North | 1,258 | 11.5 [8.5 - 15.3] |  |
| East | 2,118 | 41.7 [35.0 - 48.7] |  |
| South | 851 | 29.3 [22.9 - 36.5] |  |
| Central | 1,264 | 10.3 [7.6 - 13.8] |  |
| **Facility of ANC** |  |  | **<0.001** |
| Any private/other facility | 1,000 | 46.4 [41.5 - 51.5] |  |
| Public facility only | 5,559 | 28.2 [25.0 - 31.8] |  |
| **ANC provider** |  |  | 0.237 |
| Unskilled provider | 53 | 14.6 [2.5 - 53.0] |  |
| Skilled provider | 6,506 | 32.2 [29.1 - 35.4] |  |
| **Timing of first ANC** |  |  | **<0.001** |
| First trimester | 1,430 | 37.0 [32.9 - 41.3] |  |
| Second trimester | 4,263 | 31.8 [27.9 - 36.0] |  |
| Third trimester | 866 | 23.0 [18.2 - 28.5] |  |
| **Number of ANC visits** |  |  | **<0.001** |
| 1-3 | 3,242 | 24.2 [20.7 - 28.1] |  |
| 4+ | 3,317 | 38.5 [34.9 - 42.4] |  |

Note: p-value of chi-square test, n: unweighted frequency, %: weighted percentages
95%CI: 95% confidence interval, ANC: antenatal care, PLHIV: people living with HIV

## Equity analysis

### Absolute gaps and relative ratios

We assessed inequalities in HIV testing and receipt of HIV test results during ANC across four PROGRESS-Plus dimensions (Table 3). The largest absolute gap was by education (68.7 percentage points [pp] between those with higher education and those with primary education), followed by household wealth (59.0 pp between the richest and poorest quintiles) (Figure 3). Geographic gaps were also notable; urban women were 2.7 times more likely to be tested than rural women (absolute gap: 34.1 pp), and the West region had a fourfold advantage over the Central region (42.8% vs. 10.3%). Relative ratios across all four dimensions ranged from 2.7 to 8.1.

**Fig. 3.**
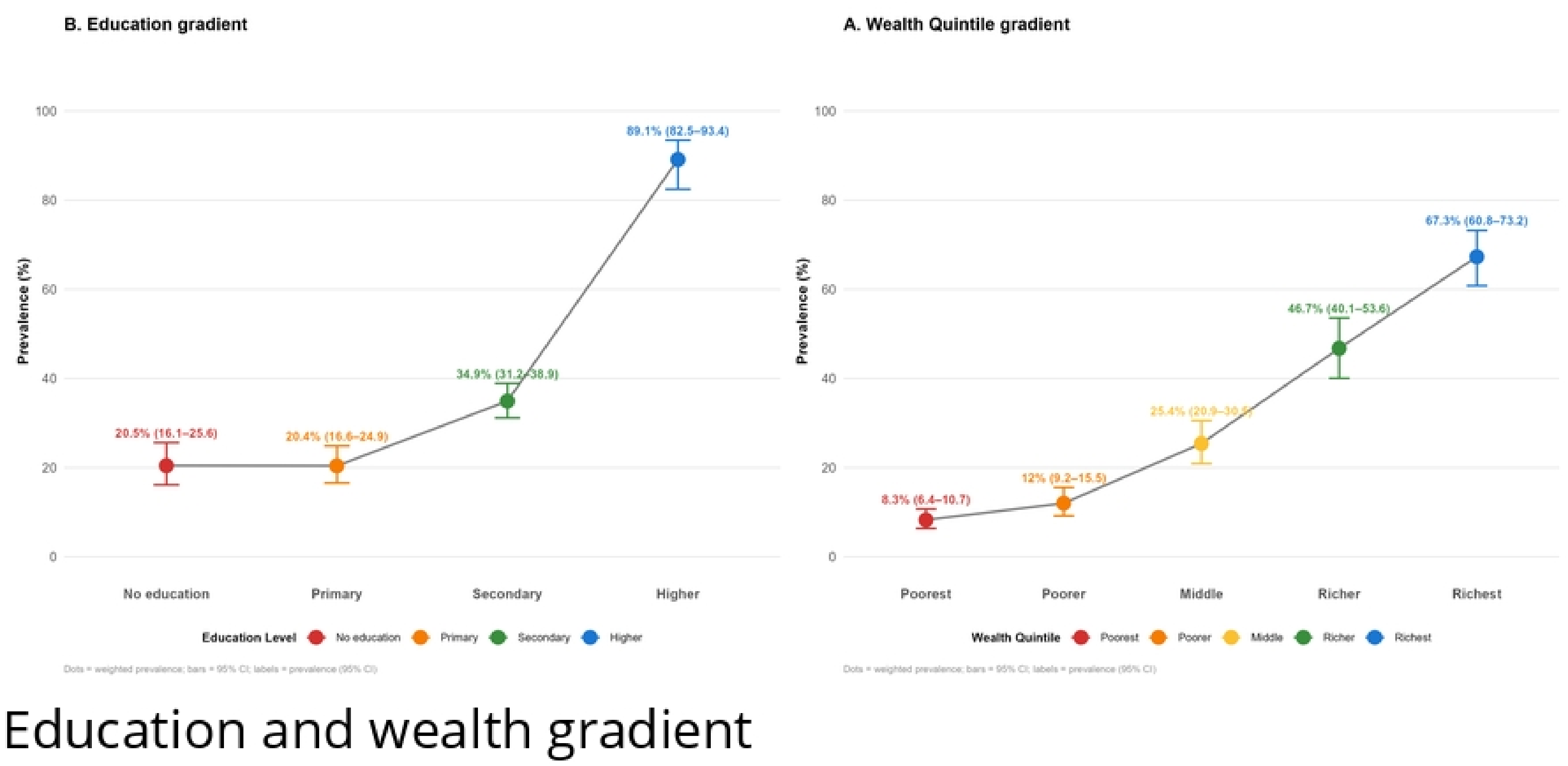
Education and wealth equity gradients in HIV testing and receipt of HIV results during antenatal care, DRC DHS 2023 – 2024.

**Table 3.** Absolute and relative equity gaps in HIV testing and receipt of results during antenatal care across selected PROGRESS-Plus dimensions.

| **Dimension** | **Highest group (%)** | **Lowest group (%)** | **Absolute gap (pp)** | **Relative ratio** |
|---|---|---|---|---|
| Wealth quintile | 67.3 (Richest) | 8.3 (Poorest) | 59.0 | 8.1 |
| Education level | 89.1 (Higher education) | 20.4 (primary education) | 68.7 | 4.4 |
| Residence | 54.2 (Urban) | 20.1 (Rural) | 34.1 | 2.7 |
| Region | 42.8 (West region) | 10.3 (Central region) | 32.5 | 4.2 |

### Equity gradients of education and wealth

**Fig. 3**. shows the shape of the equity gradients underlying the gaps quantified in Table 3. For wealth (Panel A), HIV testing prevalence increased monotonically from 8.3% in the poorest quintile to 67.3% in the richest, with the steepest rise between the middle (25.40%) and richer (46.7%) quintiles, suggesting a threshold effect in the upper wealth quintiles. For education (Panel B), prevalence remained similarly low among women with primary education and no education(20.4% and 20.5%, respectively), then rose to 34.9% for secondary education and sharply to 89.1% for higher education.

### Determinants of HIV testing and receipt of results during ANC

We conducted bivariate and multivariable logistic regression with a hierarchical modelling approach to identify factors independently associated with HIV testing and receipt of results during ANC. In the final multivariable model (Table 4), we entered predisposing factors first, followed by enabling and health system factors.

**Table 4.** Bivariate and multivariable logistic regression analysis of factors associated with HIV testing and receipt of results during ANC in DRC DHS 2023 – 2024, n=6559.

| **Characteristic** | **Crude OR<br>[95% CI]** | **Model 1<br>aOR [95% CI]** | **Model 2<br>aOR [95% CI]** | **Final model 3<br>aOR [95% CI]** | **p-value<br>LR test** |
|---|---|---|---|---|---|
| **PREDISPOSING FACTORS** |  |  |  |  |  |
| **Age group at time of pregnancy (in years)** |  |  |  |  | **0.002** |
| <20 | 0.67 [0.51, 0.89] | 0.53 [0.39, 0.72] | 0.64 [0.44, 0.93] | 0.61 [0.42, 0.89] |  |
| 20-34 | 1.28 [0.99, 1.67] | 0.99 [0.77, 1.28] | 1.02 [0.76, 1.35] | 1.00 [0.75, 1.34] |  |
| 35-49 | REF | — | — | — |  |
| **Education level** |  |  |  |  | **<0.001** |
| No education | 0.48 [0.35, 0.66] | 0.47 [0.34, 0.65] | 1.18 [0.84, 1.65] | 1.20 [0.86, 1.67] |  |
| Primary | 0.48 [0.36, 0.63] | 0.48 [0.35, 0.65] | 0.93 [0.67, 1.30] | 0.95 [0.68, 1.33] |  |
| Secondary | REF | — | — | — |  |
| Higher | 15.2 [8.51, 27.3] | 10.6 [5.77, 19.4] | 3.91 [2.23, 6.86] | 3.61 [2.07, 6.29] |  |
| **Discriminatory attitude towards PLHIV** |  |  |  |  | **<0.001** |
| Yes | REF | — | — | — |  |
| No | 4.08 [3.17, 5.26] | 3.57 [2.82, 4.52] | 2.59 [2.04, 3.28] | 2.61 [2.06, 3.30] |  |
| **Marital status at time of survey** |  |  |  |  | 0.732 |
| Not married or cohabiting | 1.16 [0.90, 1.49] | 1.29 [0.98, 1.71] | 1.04 [0.77, 1.40] | 1.05 [0.78, 1.42] |  |
| Married or cohabiting | REF | — | — | — |  |
| **ENABLING FACTORS** |  |  |  |  |  |
| **Household wealth quintile** |  |  |  |  | **<0.001** |
| Poorest | 0.04 [0.03, 0.07] | — | 0.17 [0.10, 0.30] | 0.18 [0.10, 0.31] |  |
| Poorer | 0.07 [0.04, 0.10] | — | 0.21 [0.12, 0.35] | 0.21 [0.13, 0.36] |  |
| Middle | 0.17 [0.11, 0.24] | — | 0.38 [0.24, 0.60] | 0.40 [0.25, 0.63] |  |
| Richer | 0.43 [0.29, 0.63] | — | 0.74 [0.49, 1.11] | 0.77 [0.51, 1.17] |  |
| Richest | REF | — | — | — |  |
| **Regional group** |  |  |  |  | **<0.001** |
| West | REF | — | — | — |  |
| North | 0.17 [0.12, 0.26] | — | 0.35 [0.23, 0.52] | 0.34 [0.23, 0.52] |  |
| Central | 0.15 [0.10, 0.23] | — | 0.26 [0.16, 0.42] | 0.26 [0.16, 0.43] |  |
| South | 0.55 [0.37, 0.82] | — | 0.49 [0.34, 0.70] | 0.48 [0.32, 0.72] |  |
| East | 0.95 [0.67, 1.36] | — | 1.58 [1.09, 2.28] | 1.62 [1.12, 2.35] |  |
| **Traditional media exposure** |  |  |  |  | 0.977 |
| Not exposed | REF | — | — | — |  |
| Exposed | 3.09 [2.44, 3.92] | — | 1.02 [0.77, 1.36] | 1.00 [0.75, 1.33] |  |
| Digital exposure |  |  |  |  | **<0.001** |
| No digital exposure | REF | — | — | — |  |
| Digital exposure | 6.15 [4.90, 7.72] | — | 1.81 [1.43, 2.29] | 1.78 [1.42, 2.24] |  |
| **Access to a health facility** |  |  |  |  | 0.467 |
| Barrier present | REF | — | — | — |  |
| No barrier | 2.07 [1.67, 2.57] | — | 1.10 [0.85, 1.42] | 1.10 [0.85, 1.42] |  |
| **Residence** |  |  |  |  | **0.001** |
| Urban | REF | — | — | — |  |
| Rural | 0.21 [0.15, 0.30] | — | 0.59 [0.43, 0.79] | 0.59 [0.43, 0.81] |  |
| **HEALTH SYSTEM FACTORS** |  |  |  |  |  |
| **Facility of ANC** |  |  |  |  | 0.416 |
| Public facility only | REF | — | — | — |  |
| Any private/other facility | 2.20 [1.76, 2.76] | — | — | 1.11 [0.86, 1.45] |  |
| **ANC provider** |  |  |  |  |  |
| Unskilled provider | 0.36 [0.06, 2.10] | — | — | — |  |
| Skilled provider | REF | — | — | — |  |
| **Timing of first ANC** |  |  |  |  | 0.566 |
| First trimester | 1.26 [1.01, 1.59] | — | — | 1.0 [0.75, 1.32] |  |
| Second trimester | REF | — | — | — |  |
| Third trimester | 0.64 [0.47, 0.86] | — | — | 0.82 [0.57, 1.18] |  |
| **Number of ANC visits** |  |  |  |  | **0.002** |
| 1-3 | 0.51 [0.42, 0.62] | — | — | 0.68 [0.53, 0.86] |  |
| 4+ | REF | — | — | — |  |

Note: crude OR: crude odds ratio, aOR: adjusted odds ratio, ref: reference, 95% CI: 95% confidence interval
ANC: antenatal care, PLHIV: people living with HIV

In the final model 3, we found that age group was significantly associated with HIV testing uptake (p=0.002). Women <20 years had 39% lower odds of being tested for HIV and receiving their results during ANC than women 35–49 years (aOR=0.61, 95%CI: 0.42–0.89). Women with higher education had higher odds of HIV testing and receipt of results compared with those with secondary education (aOR=3.61, 95%CI: 2.07–6.29). No education and primary education did not differ after adjustment.

Women reporting no discriminatory attitudes towards people living with HIV had higher odds of HIV testing during ANC than those expressing discriminatory attitudes (aOR=2.61, 95%CI: 2.06–3.30). Compared with women in the richest quintile, those in the poorest had 82% lower odds of HIV testing (aOR=0.18, 95%CI: 0.10–0.31). Women with digital exposure had 78% higher odds of HIV testing during ANC than those without digital exposure (aOR=1.78, 95% CI: 1.42–2.24). Women living in rural areas had 41% lower odds of HIV testing and of receiving results than those in urban areas (aOR=0.59, 95%CI: 0.43–0.81). Women attending 1–3 ANC visits had 32% lower odds of HIV testing and receiving results compared with those attending 4 or more visits (aOR=0.68, 95% CI: 0.53–0.86), but timing of the first ANC visit and facility of ANC were no longer significantly associated with testing.

## Discussion

Using data from 6,559 women aged 15–49 years who had a live birth in the 24 months preceding the 2023–2024 DRC Demographic and Health Survey (DHS) and received ANC, this study highlights a substantial missed opportunity for PMTCT. Only one-third of participants had been tested for HIV and received their results, revealing gaps in integrated PMTCT service delivery and persistent socioeconomic and geographic inequalities, particularly by education and household wealth. These findings underscore the need for equity-focused approaches that strengthen HIV testing within ANC while addressing social, economic, geographic, and health-system barriers.

Among ANC users, we found a low uptake of HIV testing and of receipt of results, indicating that ANC attendance alone does not guarantee universal access to essential HIV services. This is concerning because HIV testing during ANC is the entry point for prevention of mother-to-child transmission and contributes to achieving the first UNAIDS 95 target [4]. This gap likely reflects a combination of demand– and supply-side barriers, despite the DRC’s adoption of WHO-recommended PMTCT policies, including routine HIV testing during ANC and lifelong antiretroviral therapy for pregnant women living with HIV (Option B+) [12,19]. The National Multisectoral Program for the Fight Against HIV/AIDS (PNMLS) has reported persistent implementation challenges, including insufficient resources, inadequate financing for provincial HIV structures, incomplete service coverage, stigma, and weak strategic coordination [12]. These challenges may be compounded by conflict-related disruptions, geographical barriers, poverty, reliance on external funding, and limited HIV awareness [12,13]. Although the observed prevalence appears higher than the 13.0% reported in the 2013– 2014 DRC DHS [15]differences in study populations and denominators limit direct comparison, and the results remain insufficient to meet the 2030 elimination of mother-to-child transmission targets [43]. Internationally, the DRC’s coverage observed in this study remains substantially below the pooled estimate of approximately 63% reported across 17 sub-Saharan African countries [44] and below coverage reported in several countries with established routine ANC HIV testing approaches, including Cambodia [45], Cuba [46] and Ireland [47]. This suggests that strengthening the implementation of existing PMTCT policies remains essential in the DRC.

The observed inequalities suggest that ANC HIV testing in the DRC is shaped by intersecting social and structural factors. Lower uptake among younger women may reflect concerns about confidentiality, provider judgement, and limited autonomy, consistent with findings from other sub-Saharan African and Asian settings [44,45,48–50]. Education may influence testing through health knowledge and women’s ability to navigate health services, underscoring the need for policies that improve equitable access, consistent with evidence from sub-Saharan Africa and Southeast Asia [44,45,48,51]. The persistence of discriminatory attitudes towards PLHIV as a barrier suggests that improving service availability alone may be insufficient [28,30,50,52–54]. Fear of disclosure, discrimination, or social rejection may discourage women from testing even when services are accessible [50,52–54]. These findings underscore the importance of adolescent-friendly, confidential, non-judgemental ANC services, together with community interventions that address HIV-related stigma. [50,55,56]. The socioeconomic gradient also indicates that nominally free HIV testing does not necessarily remove financial barriers to accessing services [29,39,57,58]. Transport costs, time away from income-generating activities, and other opportunity costs may disproportionately affect women from poorer households, although they were not measured in this study [39,49,52]. Similarly, the association between rural residence and lower testing uptake aligns with evidence from Kenya and Ethiopia [59,60] and may reflect differences in geographical accessibility, service availability, staffing, and health-system capacity [61–63]. Digital access was also associated with testing, suggesting that digital communication may offer an additional pathway to improve awareness and engagement with maternal health services [25,64,65]. However, relying on digital approaches alone could widen existing inequalities among women with limited connectivity, lower digital literacy, or poor access to mobile technologies [25,64,65].

Together, these findings align with Andersen’s Behavioural Model of health service utilisation, which emphasises the role of enabling resources in shaping care-seeking behaviour [21,23,66,67].

Socioeconomic position, geographic accessibility, and access to information may therefore influence women’s ability to benefit from available health services. At the same time, these factors should not be considered in isolation from health-system characteristics, as commodity availability, staffing, financing, service integration, and quality of care determine whether women can access HIV testing once they attend ANC [9,12,62,68]. Several expected associations, including marital status[44,51], perceived barriers to healthcare access [39,49] and timing of ANC initiation [35,69] were not independently associated with testing after adjustment. Their effects may therefore be mediated or attenuated by broader socioeconomic and geographic determinants rather than acting as independent barriers, although cross-sectional design limits causal interpretation. These findings have several programme implications. First, routine monitoring of the PMTCT cascade should be strengthened by using equity-disaggregated indicators by province, education, household wealth, and residence, rather than relying on aggregate coverage alone [70,71]. Second, HIV testing should be more consistently integrated into ANC [17,18,72], supported by sustainable financing, adequate staffing, and reliable availability of testing commodities [12,62,63]and effective linkage to test results and PMTCT care [17,73]. Third, community awareness and stigma-reduction interventions should be strengthened, particularly for adolescents and populations facing geographic or socioeconomic barriers [41,50,54,55]. Digital interventions could complement these approaches through SMS reminders for ANC appointments and follow-up visits, alongside mobile health messages providing information on HIV testing during pregnancy, receipt of test results, and access to PMTCT services [64,65]. These interventions should protect confidentiality, use locally appropriate languages, and account for unequal access to mobile phones and digital services [25,64]. Finally, strengthening integrated ANC testing is consistent with WHO’s global move towards the triple elimination of mother-to-child transmission of HIV, syphilis, and hepatitis B [74,75]. WHO’s 2025 guidance promotes integrated, person-centred services for triple elimination, and WHO has prequalified a bundled set of rapid diagnostic tests for HIV, HBV, and syphilis[74], providing an additional opportunity to integrate screening within ANC.

## Strengths and Limitations

This study has several strengths. It used the latest nationally representative DRC household survey data (DHS 2023–2024)[14], collected through a standardized, validated multi-stage stratified cluster design, making the results generalizable to women of reproductive age who received ANC nationally [14,34]. It applied a theoretically grounded framework that combined Andersen’s Behavioural Model with the PROGRESS-Plus equity framework, addressing the need for more equity-centred evaluations of PMTCT programmes [21,57,70]. The hierarchical model-building strategy quantified the contribution of predisposing, enabling, and health-system factors to the explained variance, moving beyond individual risk factors to examine the underlying structure of inequality [32,51]. The composite outcome testing for HIV and receiving results provides a more meaningful measure of the first UNAIDS 95 target [4,17,43,76] and the PMTCT cascade than testing alone, since testing without results cannot support informed decision-making or linkage to treatment [17,73,77]. Restricting the analysis to births in the two years preceding the survey, rather than the full five-year recall period, reduced recall bias [14,34,78].

Several limitations should also be recognised. The cross-sectional design precludes causal inference, as it does not establish temporal relationships between determinants and testing uptake, and observed associations may be affected by residual confounding from factors not captured in the DHS [14,79]. All variables relied on self-report, which may be subject to social desirability or recall bias, including overreporting of HIV testing or ANC attendance [34,78]. The DRC DHS 2023–2024 did not collect data on several health-system determinants, including whether counselling or provider-initiated testing was offered, test kit availability, HIV knowledge scores, or detailed measures of women’s autonomy, and these missing confounders may bias estimated associations and limit the model’s scope[14]. Restricting the sample to women with a live birth in the preceding 24 months reduced the sample size, although it remained sufficient [79]. No sensitivity analyses or interactions were assessed. The stigma variable was based on a small set of attitudinal questions and may not capture enacted, anticipated, or internalized stigma, which more detailed but unavailable tools could assess [28,30,50,55]. Finally, women who did not attend ANC—an estimated 10–15% of pregnant women in the DRC were not asked about HIV testing, meaning the analysis excludes the most marginalized women and that true population-level testing coverage during pregnancy is likely lower than the estimated 32.0% [14].

## Conclusion

Only 32.0% of women were tested for HIV and received their results during their most recent pregnancy during ANC, highlighting substantial missed opportunities for PMTCT service delivery. HIV testing uptake is markedly inequitable and shaped by socioeconomic and structural factors. Women in the richest wealth quintile were about eight times more likely to be tested and receive the results than those in the poorest, with additional disadvantages linked to higher education, rural residence, adolescence, and stigma. Closing this gap requires complementary action to address socioeconomic and structural inequities while strengthening the health system. This includes reducing indirect barriers that disproportionately affect poorer women, while ensuring sustainable financing, reliable procurement and supply of HIV testing commodities, adequate staffing, community awareness and stigma reduction, and consistent HIV testing within ANC services. Addressing both women’s barriers and service constraints is essential to improve equitable HIV testing and to accelerate progress towards the UNAIDS 95-95-95 and EMTCT targets.

## Data Availability

The data used in this study are from the 2023–2024 Democratic Republic of the Congo Demographic and Health Survey (DHS). The dataset is publicly available through the Demographic and Health Surveys Program website to researchers who meet the applicable registration data access requirements. The authors did not collect the primary data used in this study.

https://zenodo.org/records/25088320

## Acknowledgments

The authors thank the Demographic and Health Surveys (DHS) program for providing access to the 2023–2024 Democratic Republic of the Congo Demographic and Health Survey data used in this study. We thank the Institute of Tropical Medicine in Antwerp, Belgium, for the DHS data analysis course the first author attended in 2026.

The authors also acknowledge support from the Belgian Directorate General for Development Cooperation and Humanitarian Aid (DGD) and Médecins Sans Frontières Operation Centre Geneva (MSF OCG) during the authors’ postgraduate studies.

## Supporting information

**S1 Fig. 1. Adapted and combined Andersen’s behavioural model and PROGRESS-Plus frameworks**.

This figure presents the framework used in the study, guided by Andersen’s Behavioural Model of Health Service Utilisation and the PROGRESS-Plus framework [21,22] to select variables needed for the study. These frameworks were combined to examine not only the determinants of HIV testing during ANC in the DRC, but also the equity dimensions of access to HIV testing services. Integrating these models enabled the study to capture individual and systemic influences on HIV testing, as well as disparities across population groups, by explaining who was left behind and why.

**S2 Fig. 2. Flowchart of participant selection, DRC DHS 2023-2024**.

Fig. 2 shows the flow of data selected for the analysis. Overall, 6,559 women were included in this study to define the outcome. The outcome was defined as binary (yes, no), with 1,434 who tested and received the result being (yes), and (no) if reported not being tested, 4982 and if tested but did not receive the result, 143. The unit of analysis included women who had a live birth in the 2 years preceding the survey, attended at least one ANC visit during their recent pregnancy, and had a valid HIV test result. All women who did not meet the above criteria were excluded.

**S3 Fig. 2. Education and wealth equity gradients in HIV testing and receipt of HIV results during antenatal care, DRC DHS 2023 – 2024**.

Fig. 3 shows the shape of the equity gradients underlying the gaps quantified in Table 3. For wealth (Panel A), HIV testing prevalence increased monotonically from 8.3% in the poorest quintile to 67.3% in the richest, with the steepest rise between the middle (25.40%) and richer (46.7%) quintiles, suggesting a threshold effect in the upper wealth quintiles. For education (Panel B), prevalence remained similarly low among women with primary education and no education(20.4% and 20.5%, respectively), then rose to 34.9% for secondary education and sharply to 89.1% for higher education.

**S4 Table. Variable selection from DHS DRC 2023 – 2024.**

This table represents the different variables selected from the DHS DRC dataset and how they were combined for the analysis.

**S5 R code used for analysis of the study.**

This file represents the R code used for data analysis.

